# Research challenges among health professions academic staff and postgraduate students in the United Kingdom and Palestine: Protocol for a sequential explanatory mixed-methods study

**DOI:** 10.64898/2026.12.01.26369440

**Authors:** Ahmed Nijim, Karen Knapp, Kinan Mokbel

**Affiliations:** Department of Health and Care Professions, Faculty of Health and Life Sciences, University of Exeter, Exeter, United Kingdom; Department of Nursing, Faculty of Applied Medical Sciences, Al-Azhar University, Gaza Strip, Palestine

**Keywords:** research capacity, health professions education, postgraduate research, academic staff, mixed methods, United Kingdom, Palestine

## Abstract

Research participation in health professions higher education is shaped by competing demands, institutional support and the wider research environment, yet similar reported barriers may have different explanations across settings. This protocol describes a sequential explanatory mixed-methods study involving academic staff and postgraduate students in the United Kingdom and Palestine. We are distributing two expert-informed online questionnaires through university and professional networks. Recruitment began in both settings on 3 August 2026 and will close on 3 February 2027. The original planning estimate of 600 respondents will not be treated as an achieved target or as justification for statistical power; the pre-analysis plan prioritises item-level descriptions and uncertainty, with exploratory country contrasts only where sample sizes and item comparability permit. After survey recruitment and descriptive analysis, purposively selected volunteers will be interviewed to explain selected quantitative patterns. The interview plan initially aims for approximately 15 participants in each country-by-cohort group, totalling 60 individual interviews, with information power guiding final recruitment within the original planning allowance. The two phases will be integrated through joint displays that distinguish shared patterns from context-specific explanations. No interviews or substantive outcome analyses have yet been conducted. Formal ethical approval was granted by the University of Exeter Medical School and Health and Care Professions Research Ethics Committee on 6 May 2026 (application 12093760). The study aims to identify context-sensitive priorities for developing research capacity in health professions higher education.

## Introduction

Research capacity in health professions higher education is not simply a matter of individual methodological skills. Participation also depends on protected time, accessible infrastructure and supportive scholarly relationships. Research capacity-development and research-environment syntheses suggest that institutional mechanisms interact and that ostensibly similar interventions may operate differently across contexts [1,2]. This distinction matters for academic workforce development: additional methods training may have limited value when workload and organisational arrangements prevent people from putting new skills into practice.

Empirical research in the UK documents uneven research opportunities among nurses, midwives and allied health professionals. A UK-wide survey and an institution-based survey have identified limitations associated with available time, perceived research culture and access to support [3,4]. Studies of clinical academic pathways also highlight challenges in mentoring, career progression and institutional recognition, with experiences differing across professional groups [5,6]. These findings suggest that even systems with established funding and research career structures may distribute opportunities unequally. However, much of the UK evidence concerns clinicians and clinically academic staff rather than university-based academic staff and postgraduate students considered together.

Research engagement in Palestine needs to be understood within a different institutional and resource context. Published assessments of the Palestinian health research system report fragmented stewardship, resource constraints and difficulties establishing research capacity and governance [7–9]. Such system-level evidence helps explain the setting but does not establish how individual postgraduate students and academic staff experience support or make decisions about research activity. Nor should findings from one geographic area, university, or health profession be uncritically generalised to every Palestinian institution.

The important analytical question is not only whether respondents identify barriers such as insufficient time or mentoring, but what those barriers mean within their institutions. Teaching and clinical workloads may constrain research in one setting, whereas access to materials, organisational infrastructure or other contextual conditions may shape similar experiences elsewhere. Resource access, institutional support and opportunities for scholarly participation therefore provide sensitising concepts for interpreting participants’ accounts. The study will not assume that these explanations apply uniformly to everyone within either country.

The purpose of the UK–Palestine comparison is thus explanatory rather than competitive. The study is designed to examine the experiences of participating groups in contrasting higher education contexts, not to rank national systems or estimate representative national prevalence. Voluntary non-probability recruitment limits population inference. Mixed-methods research requires explicit justification of how the quantitative and qualitative components will be integrated, an aspect frequently inadequately reported in health services research [10]. In the present explanatory sequential design, survey patterns will inform subsequent interviews, and the two forms of evidence will be integrated during interpretation.

### Study aim and research questions

This study aims to examine research challenges and perceived research support among academic staff and postgraduate students in healthcare professions in the UK and Palestine, and to identify feasible priorities for research capacity development in each setting.

The research questions are: (1) What research-related constraints and available forms of support are reported by participating academic staff and postgraduate students in the UK and Palestine,? (2) How do interview participants explain similarities and differences in the institutional and wider circumstances of those experiences? The emphasis is on an interpretable contrast between recruited groups, not an estimate of national prevalence.

Exploratory questions concern the role of academic or postgraduate stage, research experience and discipline in reported research engagement; institutional support, mentoring, resources and governance; and forms of capacity-building that participants regard as feasible. Because the two questionnaires contain differently worded measures, cross-cohort comparisons will be made only for demonstrably comparable items and will not be forced into a common unvalidated scale. No causal effect of country or change in research output will be estimated.

## Materials and methods

### Study design and setting

This explanatory sequential mixed-methods study includes two cross-sectional online questionnaires (academic staff and postgraduate students), followed by a descriptive review of questionnaire findings, semi-structured interviews and integrated interpretation (Fig. 1). Survey recruitment is underway in both the United Kingdom (UK) and Palestine. It is coordinated by the University of Exeter and takes place through higher education departments, postgraduate programme leads, heads of department, research leads, institutional mailing lists and professional or academic contacts known to the research team. The interview phase will follow completion and initial descriptive analysis of the questionnaire phase. Survey patterns, considered alongside relevant literature, will be used to determine which issues merit more detailed qualitative explanation. The study involves adult academic staff and postgraduate students in healthcare-related disciplines, not patients or clinical interventions. Country is operationalised as the country of academic employment (staff) or study (postgraduates), with any inconsistent responses dealt with under prespecified data-quality rules.

**Fig 1.**
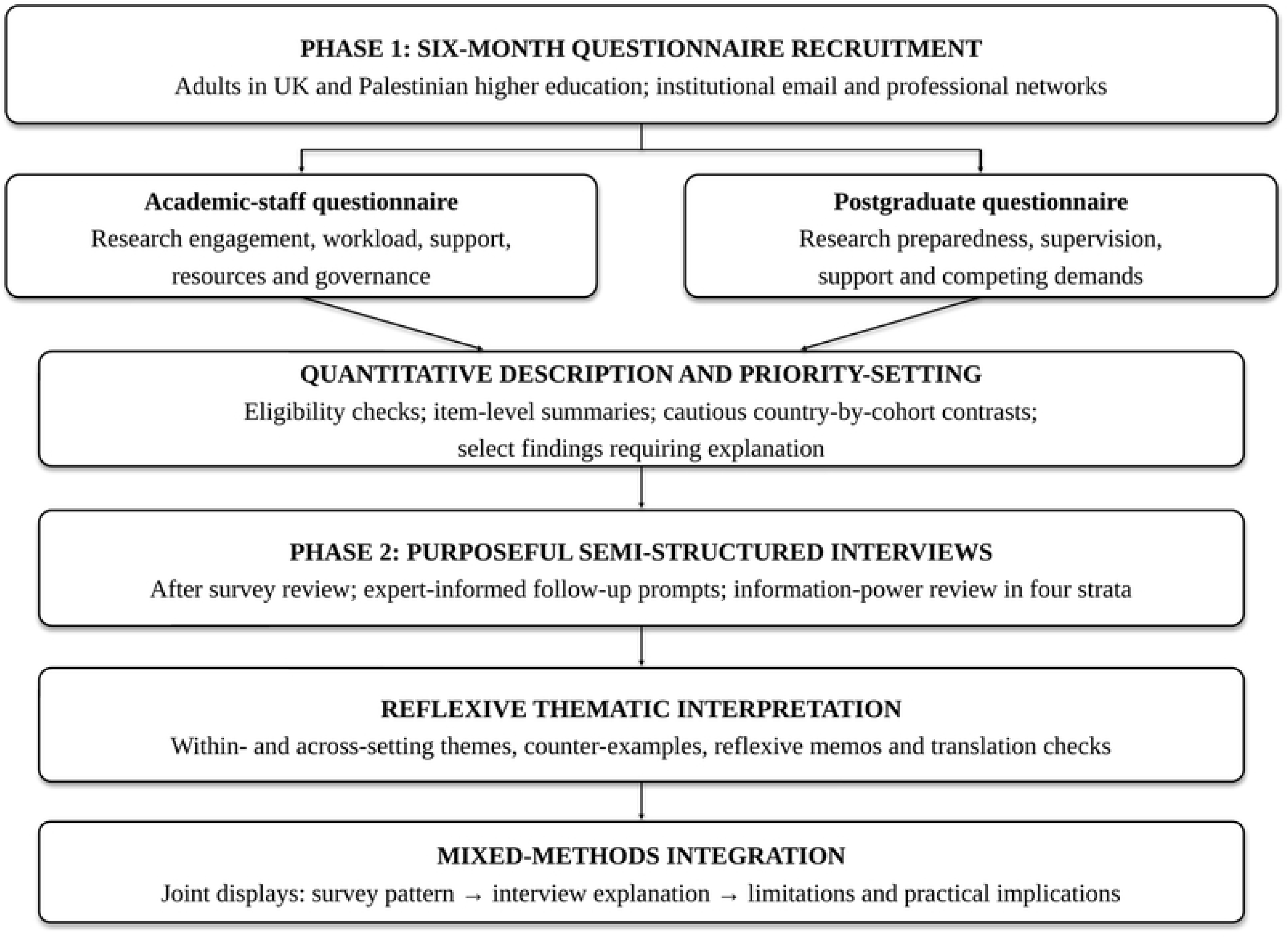
Sequential explanatory mixed-methods study design. Questionnaire recruitment runs from 3 August 2026 to 3 February 2027 in both settings; survey summaries guide subsequent interviews, and the two phases integrate through joint displays.

Formal ethical approval was granted by the University of Exeter Medical School and Health and Care Professions Research Ethics Committee on 6 May 2026 (application 12093760, version 1.0), following independent methodological review. The application was submitted on 13 January 2026, and the approval covers a project period ending on 1 August 2027. We first distributed survey invitations in both the UK and Palestine on 3 August 2026 and received completed questionnaires that day. The six-month questionnaire recruitment period is scheduled to end in both settings on 3 February 2027. The six-month recruitment window and flexible interview numbers describe operational procedures within the approved study. The questionnaire phase will be followed by a descriptive review, semi-structured interviews, and integrated interpretation in 2027. As at 25 October 2026, no substantive survey-outcome analysis or interviews had been conducted. Actual dates and any material departures from this protocol will be documented in the subsequent report. Significant changes to approved procedures will be referred for further ethics review where required.

### Eligibility and participant groups

Eligible participants are adults aged at least 18 years who are affiliated with a university or higher education institution in the UK or Palestine and who belong to the relevant healthcare-related academic-staff or postgraduate-student population. Prior publication experience is not required. Respondents will be classified according to pre-specified eligibility criteria, not merely the form they completed. Postgraduate respondents must be enrolled on an eligible taught or research postgraduate programme in a healthcare-related discipline. Eligibility will be assessed from the programme-level and institutional information collected, with any uncertain classifications documented before analysis. Questionnaire participation does not imply consent to an interview.

The two recruitment cohorts will remain analytically separate because academic position, programme stage and item wording differ. The postgraduate questionnaire records current level of study (MSc, MRes, PhD or other), allowing eligibility to be assessed against the approved postgraduate criteria. A prespecified classification log will record eligibility decisions using available survey variables, along with the number of uncertain or excluded records. The corresponding academic survey is assessed against current academic or research employment and the other approved criteria.

### Sampling, recruitment and anticipated sample size

Recruitment is voluntary and uses a non-probability approach. Approved invitations are circulated by email through university departments, postgraduate programme leads, heads of department, research leads, administrators and academic or professional contacts in both countries. Gatekeepers may forward invitations without disclosing membership of their mailing lists to the researchers. Recruitment began in both settings on 3 August 2026 and will close on 3 February 2027, regardless of the final number of responses. The research team has more established recruitment contacts in Palestine, which may contribute to differential participation and coverage; this will be considered a sampling limitation, not presented as a proven explanation for all differences. Recruitment logs will document dissemination channels, dates, institutional coverage, reminders and questionnaire versions. We will not calculate a conventional response rate where the number receiving an invitation cannot be established reliably, and we will not present the results as representative of either national academic population.

The original application envisaged approximately 600 questionnaire respondents, with 100 academic staff and 200 postgraduate students in each country. This was a recruitment planning estimate, not a guaranteed minimum or a valid power justification for all questionnaire items. The present fixed-duration strategy will include all eligible respondents who participate between 3 August 2026 and 3 February 2027. The descriptive analysis was specified after recruitment began but before substantive outcome analysis, and this timing will be reported transparently. Counts, item-specific denominators and response distributions will be presented separately for the four country-by-cohort groups. For illustration, the worst-case normal-approximation 95% confidence-interval half-width of a binary proportion under independent probability sampling is approximately ±20 percentage points for n=25, ±15 for n=43 and ±10 for n=96, calculated as 1.96√(0.25/n). These are nominal precision illustrations only: volunteer recruitment, clustering and selection bias are not corrected by such intervals. A pragmatic minimum of 20 eligible respondents in each country within a cohort will be required before any exploratory numerical country contrast is considered. This is a reporting safeguard against particularly sparse comparisons, not a claim of adequate statistical power or national representativeness. Actual denominators, uncertainty and deviations from the original planning estimate will be reported. The original interview planning allowance was approximately 60 interviews, with up to about 15 in each country-by-cohort group. Initially, the team will seek 15 interviews per group, subject to eligible volunteers and information power, without exceeding the original allocation unless separately authorised. Purposive selection will seek variation in professional discipline, academic or postgraduate stage and research experience. It will prioritise perspectives relevant to interpreting prominent, ambiguous or contrasting survey patterns. After approximately six interviews per group, the team will review a coverage matrix of participant characteristics, explanatory questions, depth of accounts and contrasting cases, and reassess it after roughly every three further interviews. Recruitment may stop when information is sufficiently rich to address the relevant explanatory questions, continue towards the original allowance if needed, or stop earlier if additional participation is infeasible. Such decisions will be documented; no fixed number will be described as automatic proof of saturation or information power [11–13].

### Questionnaires and measured domains

The two researcher-developed questionnaires were informed by expert input from the UK and Palestine to improve relevance and clarity across the study settings. This input is described as content-focused review rather than formal psychometric validation, and cross-country measurement equivalence is not assumed. The questionnaires are deployed through Microsoft Forms as part of the approved study. The academic-staff instrument addresses research activity and workload, access to funds and resources, institutional research culture, mentorship and collaboration, and governance challenges. The postgraduate instrument examines research experience and preparedness, supervision, access to resources, competing responsibilities, research culture and desired support. The instruments include ordered-response and multi-select questions; completion is expected to take approximately 15–20 minutes. Table 1 specifies the main domains, their relationship to planned descriptive summaries and how survey patterns may guide the interview probes. The questionnaires and interview guides are provided as Supporting Information (S1–S4 Files).

The Supporting Information comprises the academic-staff and postgraduate-student questionnaires used for survey recruitment (S1–S2 Files), together with the semi-structured interview guides prepared for the subsequent qualitative phase (S3–S4 Files). The participant-information wording in the questionnaires reflects their preparation during the ethics review process. Formal ethical approval was granted by the University of Exeter Medical School and Health and Care Professions Research Ethics Committee on 6 May 2026 (application 12093760).

**Table 1.** Priority study domains, questionnaire content and planned mixed-methods analysis. Item descriptions reflect the deployed questionnaires; no study findings are presented.

| **Domain** | **Academic-staff questionnaire** | **Postgraduate questionnaire** | **Planned summary and qualitative follow-up** |
|---|---|---|---|
| Research time / competing demands | Heavy teaching or clinical workload; other time constraints; hours/week spent on research | Academic workload; time constraints; extent of research included in the postgraduate programme | Frequencies within each stratum; hours as appropriate. Ask how time is allocated and why demands are difficult to manage. |
| Mentorship and supervision | Mentorship quality and access; doctoral supervision involvement | Access to guidance; quality and availability of supervision or mentorship | Ordered response distributions. Ask about supervision accessibility, feedback and informal alternatives. |
| Resources and skills | Funding access; methods-training gaps; database/software access; publication fees | Training for presentation and publication; research software and literature access | Item distributions and multi-select support priorities. Ask how resource shortages influence research progress. |
| Institutional conditions/governance | Institutional research support; ethics and site access; administrative procedures | Institutional support, research culture and ethics/governance difficulty | Compare relevant items only where wording permits. Ask which administrative processes enable or obstruct research. |
| Context/collaboration/priorities | Political/economic constraints; institutional and international collaboration; proposed changes | Contextual factors; peer/academic collaboration; proposed changes | Describe contextual options without national prevalence claims. Probe feasible strategies and contrasting experiences. |

The questionnaires will not be treated as validated summative scales. Ordered agreement items will usually be tabulated in their original categories, with any dichotomised summaries clearly labelled and used only when question direction is unambiguous. Item wording, response categories, multiple-selection coding, missing options and form versions will be recorded in a data dictionary. No overall ‘research barriers’ score or cross-cohort composite will be constructed without a substantive measurement justification. Differently worded staff and student items will not be assumed equivalent. The academic-staff questionnaire records age in predefined categories beginning at 21–25 years; age will be described using the available response categories without inferring unrecorded ages. Any documented piloting, translation or material changes in item wording will be reported transparently; only substantively equivalent versions will be pooled.

Analytical strata will be defined by the approved eligibility criteria, academic or postgraduate status and country of work or study. Postgraduate eligibility will be assessed using reported study level and other approved eligibility information, while academic-staff eligibility will be based on academic employment. Any uncertain classifications will be resolved through documented pre-analysis rules. Country labels will be cross-checked against institutional location where available; unresolved discrepancies will be treated as missing for the affected comparison rather than silently reassigned. Rare categories, institutional detail and identifying free text will be suppressed or generalised in any published dataset. The team will document all recoding before examining survey outcomes.

### Questionnaire consent and interview opt-in

The approved online questionnaires provide study information and electronic consent statements before substantive questions. Questionnaire participation is voluntary, and survey responses are anonymous. Participants interested in a subsequent interview may complete a separate, optional opt-in form, providing contact details and relevant sampling characteristics for interview recruitment. These details are stored independently of questionnaire responses and are not linked to individual survey answers. Interview volunteers will be selected using their consented opt-in characteristics and the explanatory priorities identified from aggregate survey findings. Selected volunteers will receive additional study information and provide separate informed consent before the interview. As explained in the approved participant information, individual questionnaire responses cannot normally be withdrawn after submission because they cannot be identified.

### Semi-structured interviews and procedures

No interviews had taken place when this protocol was prepared. Once the questionnaire window closes, the study team will examine the descriptive patterns against the relevant literature and record why particular areas require further explanation. Separate academic-staff and postgraduate interview guides will provide a common starting point; follow-up probes will address, for example, how supervision operates in practice, how research time is negotiated and whether available institutional support can actually be accessed. Each potential interview participant will receive additional information and give separate documented consent. Interviews are planned to last approximately 45–60 minutes, primarily through a University of Exeter-approved Microsoft Teams account, with audio recording only where expressly permitted. Transcripts and researcher notes will be checked and de-identified before analysis. Any translation will be documented, and quoted extracts will be checked against source-language accounts. Audio recordings will be retained or deleted in accordance with the approved data management plan.

There are separate interview guides for academic staff and postgraduate students. Academic staff interviews explore research supervision, workload, ethics and governance procedures, support structures, opportunities for publication and practical strategies. Postgraduate interviews address research preparedness, supervision and mentorship, methods training, competing demands and contextual research opportunities. The interviewer will prioritise open questions and follow-up probes, not mechanically administer every question. The first interview questions will invite participants to identify issues in their own words. Aggregate questionnaire findings will inform subsequent probes and any refinements within the scope of the approved interview guides. Field notes and reflexive memos will document relevant contextual observations and analytic decisions.

Any required transcription or translation will be performed by members of the research team rather than external commercial services, with accuracy checking as described in the project data management plan. The language used in each interview and translation decisions will be documented in the analytic record. Participants will be reminded not to disclose identifying information about colleagues or specific institutions where this is unnecessary. The research team will avoid attributing critical remarks to identifiable workplaces in quotations. The researcher will retain an audit note of the original language, transcription, and any translated passages; the team will check quoted extracts used in publication against the original-language transcript to minimise loss of meaning.

### Quantitative analysis plan

Before examining substantive questionnaire distributions or associations, the team will approve a dated statistical analysis specification, eligibility and missing-data rules and a version-controlled data dictionary. Preparation will be limited to consent status, eligibility, form-version checks, internal field consistency, duplication indicators where assessable without disproportionate personal-data access and safe removal of identifiers. Original spreadsheets will be retained as read-only records on approved systems; anonymised or appropriately de-identified extracts will be analysed using reproducible R or Stata scripts. Since the revised plan was formulated after recruitment began but before outcome analysis, it will be described as pre-analysis specification, not as a prospectively registered plan from study inception.

The primary quantitative outcome is the distribution of responses to prespecified questionnaire items concerning research barriers and support. For each eligible country-by-cohort stratum, we will show item-specific counts, valid denominators, percentages and missingness. Ordered categories will be presented without unnecessary conversion to a numeric mean. Additional dichotomies will be considered only when pre-specified and intelligible in the context of the exact question wording. Multi-select responses will be displayed as percentages choosing each option, which may sum to more than 100%. Numerical research experience and activity measures will be described using medians and ranges or means and standard deviations where appropriate. We will distinguish non-response, ‘not applicable’ and ‘prefer not to say’. The emphasis will remain on transparent description of workload and research time, access to institutional resources and funding, quality of mentoring or supervision, research governance, and contextual barriers (Table 1).

Exploratory country contrasts will be considered within, not across, the separate academic-staff and postgraduate cohorts, and only for items with sufficiently comparable wording and response categories. No numerical comparison will be undertaken when either relevant country-by-cohort sample includes fewer than 20 eligible participants, or when sparse categories or potential disclosure make comparison inappropriate. Where a contrast is supportable, percentage-point differences may be shown with descriptive 95% confidence intervals, using Wilson intervals for binary proportions and an appropriate score-based or Newcombe method for differences as data permit. The 20-person threshold is a pragmatic minimum for reporting, not evidence of sufficient power; estimates will still be interpreted cautiously. Formal significance testing is not necessary for the descriptive objective, and confidence intervals will not be portrayed as correcting selection bias. Staff and postgraduate datasets will not be pooled merely to increase apparent sample size.

Adjusted modelling is not a planned primary analysis. Any exploratory ordinal or binary regression would require sufficient outcome events, country-specific observations and institutional spread for the number of prespecified parameters; otherwise it will be omitted.

There will be no automated stepwise variable selection or unvalidated summary scale. Missing observations will not be imputed without a separately justified sensitivity analysis. A pre-analysis report will record the number of attempted comparisons, suppressed small cells and the treatment of uncertain eligibility. When institution-level dependence cannot be estimated safely or reliably, this limitation will be acknowledged rather than ignored. Results will not be interpreted as causal effects of country.

### Qualitative analysis plan

Interview transcripts will be analysed using reflexive thematic analysis, with support from NVivo or another University-approved qualitative research platform. Researchers will familiarise themselves with recordings and transcripts, develop inductive codes while remaining attentive to the sensitising concepts in the study rationale, construct and refine themes and revisit complete accounts to evaluate competing interpretations. Within-stratum analysis will precede comparisons between academic staff and postgraduate students and between countries where coverage permits. Participants will not be assumed to hold a nationally representative perspective. Reflexive memoranda will document how the research team’s professional connections and assumptions influence interpretation; disconfirming or minority accounts will be sought rather than excluded. Translation choices and excerpts used in reports will be checked against the original-language source.

Team discussion of selected transcripts or coded extracts will be used to challenge interpretations, not to manufacture numerical inter-coder agreement. The decision to stop interviewing will be supported by the documented information-power reviews described in the sampling section, rather than a mechanical claim that no new themes emerge after a fixed number of interviews [11,13]. COREQ will guide reporting of interview context, researcher positioning and analytic transparency [14]. If a country-by-cohort group contains too few interviews for a defensible stand-alone thematic account, the study will use a more cautious integrated interpretation and state the limitation.

### Connecting and integrating the two phases

The explanatory sequence will be documented before any interviews are conducted. After the questionnaire window closes, the team will construct a country-by-cohort matrix using the domains in Table 1 and available item-level summaries. Candidate interview topics will be identified because they represent frequently reported barriers, apparently contrasting or unexpectedly similar descriptions, ambiguous response patterns, or issues of substantive relevance that the survey cannot explain. No topic will be selected solely because a statistical test is significant. For each selected topic, a dated integration log will record the survey item or domain, the descriptive pattern, the explanation sought, the proposed interview prompt and any relevant purposive sampling characteristic. The researchers will review this log alongside the literature and finalise probes within the approved interview guides. Interview volunteers will be selected using characteristics that can legitimately be used under their consent arrangements, not by accessing a person’s individual questionnaire answers unless specifically authorised. For example, a survey pattern concerning supervision could prompt questions about availability, feedback quality and informal alternatives. This procedure uses aggregate questionnaire findings to build the subsequent qualitative phase, without implying that individual survey responses are linked to interview records [15,16].

Following reflexive thematic analysis, the team will use joint displays to integrate the selected questionnaire patterns with explanatory themes, contrasting accounts and important uncertainties [10,15,16]. For each focal domain, the display will identify the survey observation and its denominator, the relevant interview interpretation, any divergent examples and the resulting implication or remaining unanswered question. The integrated account will distinguish convergence, elaboration, divergence and insufficient evidence. The intention is to explain how research barriers may operate in the recruited settings, not to use a small interview sample to verify national differences or to portray participants’ proposed remedies as demonstrated interventions.

### Researcher positioning and quality assurance

The lead investigator has professional links across the two study settings, while the project has senior academic supervision at the University of Exeter. These relationships offer contextual knowledge but may influence sampling access and interpretation. Field notes, positionality memos, and contrasting-case searches will challenge assumptions. An independent scientific review signed in March 2026 assessed the original mixed-methods proposal and noted that the ethics process addressed the methodological recommendations. This review is distinct from editorial peer review of the manuscript. Volunteer recruitment, markedly uneven country-specific accrual, use of researcher-developed instruments and potential social desirability in interviews are anticipated constraints that will be interpreted directly rather than concealed.

### Use of AI-assisted manuscript preparation

OpenAI ChatGPT (GPT-6) was used to assist with language refinement to portions of the author-written text. All AI-assisted content was carefully reviewed, verified, and approved by the authors, who take full responsibility for the accuracy, integrity, and final content of the manuscript.

### Ethics, confidentiality and data management

The University of Exeter Medical School and Health and Care Professions Research Ethics Committee formally approved the study on 6 May 2026 (application 12093760, version 1.0), before recruitment started on 3 August 2026. Approval is valid until 1 August 2027. Participants provide electronic questionnaire consent and will provide separate documented consent before an optional interview. Questionnaire responses are anonymous. The team collects optional interview contact information through a separate opt-in form and stores it securely, independently of questionnaire responses, with access restricted to authorised research-team members. The team will protect participants against unwanted identification, particularly when discussing institutional conditions. Any significant change to approved procedures, including data collection beyond the approval period, will be referred to the ethics committee as required before implementation.

Anonymous survey response datasets will be held on University of Exeter-approved secure storage. Personal details provided through the separate interview opt-in form will be stored in a distinct, access-restricted recruitment file and will not be linked to individual survey answers. Survey free text and institutional combinations will be reviewed for potential deductive identification before dissemination. Survey datasets, interview opt-in records, interview recordings, consent records and transcripts will be subject to role-based access permissions and separate retention rules. As specified in the project data-management plan, anonymised research data will be retained for ten years after completion, and consent forms for at least six years; audio will be removed after verified transcription and anonymisation. Any institutional requirements for documenting data-processing changes, retention or interview opt-in will be followed.

Potential harms include distress or employment-related concerns when describing research barriers, institutional practices or limited resources. Participants can decline questions or stop an interview; quotations will be checked for deductive identifiers and small-cell data will not be published where disclosure is possible. Unexpected data-protection or safeguarding concerns will be managed through University of Exeter governance channels. No individual institutional performance rankings will be produced.

### Data and materials availability

No results from participant data are reported in this Study Protocol, so there is no underlying findings dataset to deposit with this article. The two questionnaires and two interview guides are supplied as Supporting Information (S1–S4 Files). At completion, any de-identified survey data, analysis code and non-disclosive supporting materials necessary to verify published results will be considered for sharing under participant consent and applicable UK data protection rules.

Detailed interview transcripts, identifiable interview recruitment records and small identifying cells will not be made publicly accessible. Requests for ethically restricted study data can be directed to the University of Exeter Research Ethics and Governance Team for referral to the appropriate institutional research ethics or data-access authority; release decisions are made by the authorised institutional body, not unilaterally by a manuscript author. Availability will depend on approval and suitable safeguards. The exact request route and wording of the eventual results-article Data Availability Statement will be confirmed with Exeter before publication.

### Patient and public involvement

No patient or public involvement component is described in the approved study design. Participants are health professions academic staff and postgraduate students, not patients or service users; their role as research participants is distinct from involvement in study design.

### Planned reporting and dissemination

The survey phase opened in the UK and Palestine on 3 August 2026 and will close in both settings on 3 February 2027; interviewing will begin only after questionnaire data have received the planned descriptive review. Qualitative analysis and mixed-methods integration will follow during 2027, with results prepared following completion of these stages and applicable governance approvals. Planned reporting includes a recruitment and eligibility flow by country and instrument; all material changes to dates, forms and analysis procedures; item-level tables; qualitative findings; and transparent joint displays, following relevant STROBE and COREQ recommendations [14,17]. Further papers on separate phases would be pursued only where each has a distinct and sufficient substantive contribution.

## Discussion

This protocol makes a methodological and practical contribution by moving beyond a simple inventory of barriers. The same survey response may reflect different constraints in different institutions, and academic staff and postgraduate students are not interchangeable research populations. Reporting each cohort separately and then using interviews to investigate selected quantitative patterns should produce a more interpretable account of the mechanisms participants perceive. This is particularly relevant to research capacity initiatives, which may fail if interventions target individual skills while leaving organisational barriers unchanged. The intended contribution is a context-sensitive basis for prioritising support for research engagement, rather than a scorecard comparing national higher education systems. Transparent item-level estimates will identify what participating respondents report, and subsequent interviews will explore the institutional arrangements that may help explain those reports. The joint-display approach should also expose apparent contradictions rather than forcing the methods to agree. Any suggested capacity-building measures will be framed as priorities for future examination, not as interventions shown to be effective by this observational study.

The chief limitations arise from self-selected online recruitment, unequal national participation, inconsistent availability of postgraduate and staff networks and non-probability selection. Precision benchmarks cannot correct selection bias. The expert-informed questionnaires are not demonstrated to be psychometrically equivalent across countries or between staff and postgraduate cohorts. Smaller strata may preclude formal country contrasts and detailed thematic comparisons. Interview contact information is collected separately from anonymous questionnaire responses, while potentially identifying combinations of survey answers and interview quotations will be handled with appropriate confidentiality safeguards. Researcher familiarity with both settings is a source of contextual insight and potential interpretative bias. These limitations will be documented in the results report rather than treated as deficiencies to be hidden.

This is a protocol specified before any substantive outcome analysis, but after questionnaire recruitment began. Both the original recruitment estimate and the later feasibility-based analytic specification are reported to make that timing transparent. The contribution will depend on careful description, credible qualitative interpretation and appropriately limited mixed-methods integration, rather than nominal statistical significance or claims of nationally representative differences.

## Data Availability

This manuscript describes a Study Protocol and does not report any participant-level findings. Data collection is ongoing. The questionnaires and interview guides are available as Supporting Information (S1–;S4 Files). Upon study completion, relevant de-identified data and supporting analytical materials will be made available in accordance with participant consent, ethical approval and applicable data protection requirements. Data that could compromise participant confidentiality will be subject to appropriate access restrictions.

## Acknowledgments

Council of at-risk academics (CARA).

## Supporting information captions

S1 File. Academic-staff questionnaire used for survey recruitment.

S2 File. Postgraduate-student questionnaire used for survey recruitment.

S3 File. Semi-structured interview guide for academic staff.

S4 File. Semi-structured interview guide for postgraduate students.

